# A Simple Method to Estimate the Infection Rate of a Disease in the General Population from Emergency Department Data

**DOI:** 10.64898/2026.12.18.26370685

**Authors:** John M. Aronis, Ye Ye, Jessi Espino, Marian G. Michaels, Harry Hochheiser, Gregory F. Cooper

## Abstract

We present a simple, inexpensive method to estimate the prevalence of an infectious disease in the general population based on a random sample of trauma patients in a hospital emergency department. We show how to adjust for demographics and testing bias. Finally, we demonstrate the method using data from the recent COVID-19 pandemic.

## 1 Introduction

When an infectious disease affects a population, knowing the actual number of people in the general population who are infected is of fundamental importance. The infection rate (the number of infected individuals divided by the total population) is essential to computing the fatality rate, the transmission rate, and herd immunity. It can guide an effective public health response. However, because many people who are infected are asymptomatic and are not diagnosed, the infection rate can remain hidden.

During the COVID-19 pandemic, there were several efforts to estimate the infection rate in the general population. However, these were based on samples collected for other clinical purposes, voluntary testing, or convenience samples [1, 2, 3, 4], which introduced selection bias in the data.

In this report, we introduce a simple method to estimate the infection rate of a pathogen in the general population. While most methods require a large-scale public testing effort—which is generally expensive and often biased—we suggest using trauma patients in hospital emergency departments (EDs) as a convenience sample. By basing this method on the weak assumption that trauma is random (within specific age and demographic groups) it is mathematically straightforward to derive a population-level estimate of a pathogens infection rate from ED patients. Furthermore, these patients arrive at the ED autonomously and provide a readily available convenience sample. We illustrate this method using emergency department data from the year 2021 of the COVID-19 pandemic.

## 2 Data

The data we use consists of the records of 225,266 patient encounters across five hospital EDs at the University of Pittsburgh Medical Center (UPMC) for the year 2021. UPMC serves about 58% of the residents of Allegheny County Pennsylvania, a diverse, urban and suburban county, with a population of approximately 1.2 million people. We selected patients admitted with a chief complaint that contained one of several terms associated with trauma, such as *accident* and *injury*. A complete list of the terms is shown in Table 1. This selection process resulted in 33,916 records of trauma patients, 2,120 of whom were tested for COVID-19. We also screened patients for signs of acute respiratory illness (ARI). We identified these patients by the presence of ARI-related terms and phrases, such as *cough* and *sore throat*, in their patient-care report as identified by MetaMap Lite (version 3.6.2rc6 using the 2020AB UMLS Level 0+4+9 dataset) [5]. A complete list of these terms is in Table 2.

**Table 1:**
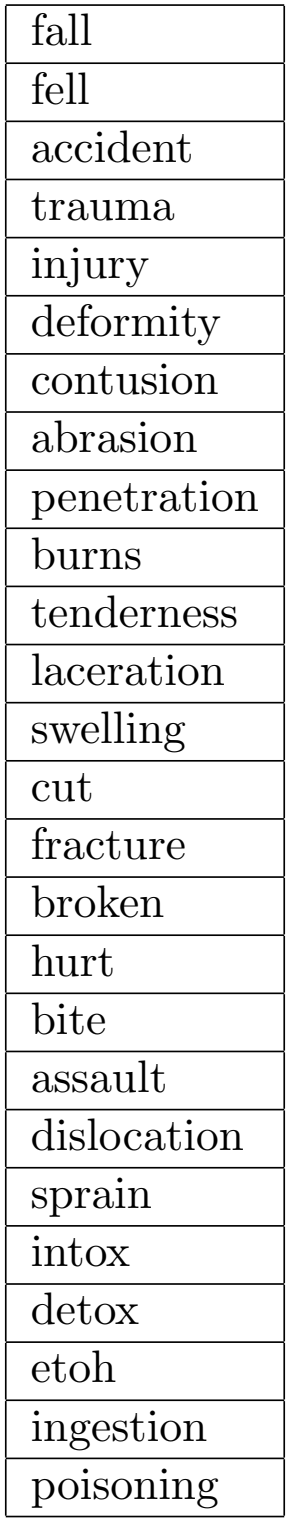
Terms in the chief complaint that we assumed to represent patient trauma.

**Table 2:**
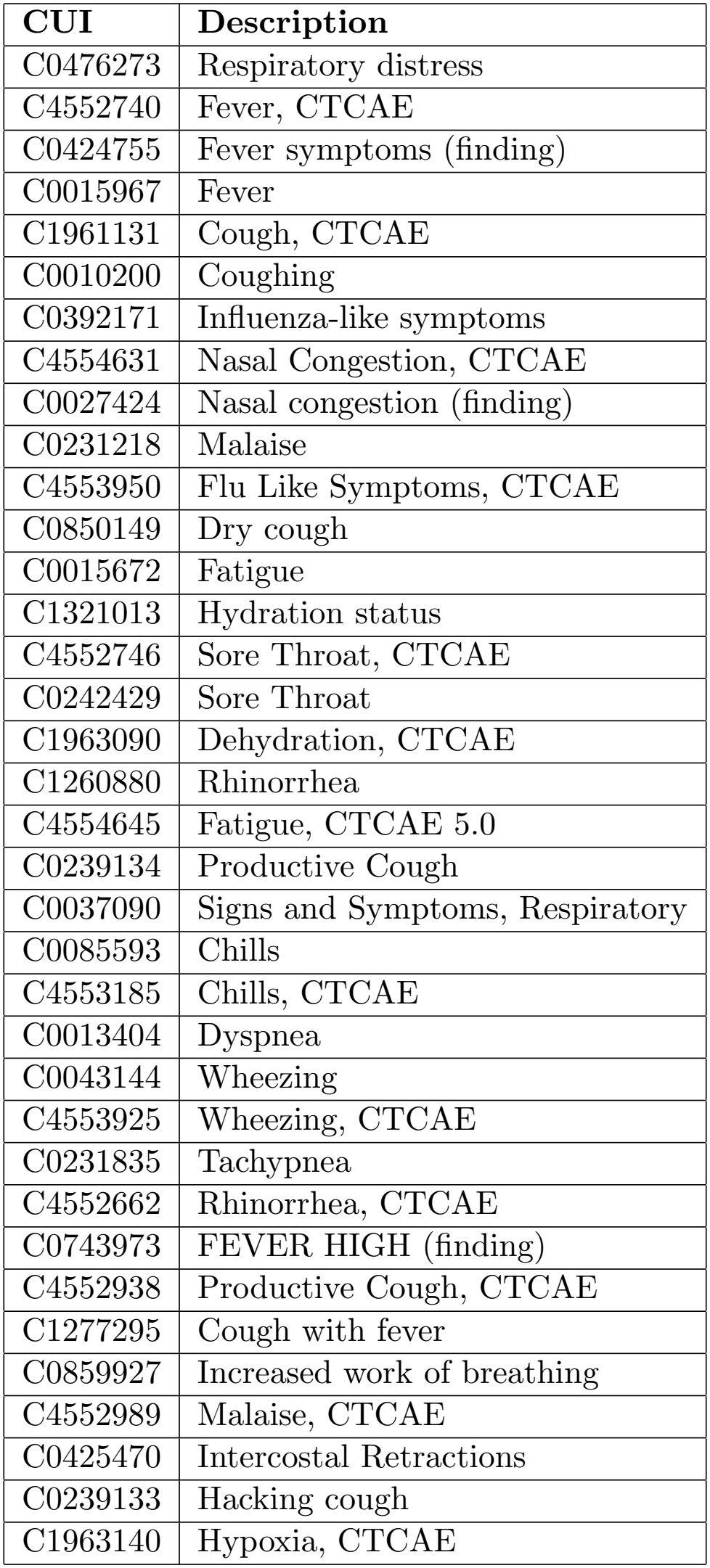
MetaMap ARI identifiers.

| **CUI** | **Description** |
|---|---|
| C0476273 | Respiratory distress |
| C4552740 | Fever, CTCAE |
| C0424755 | Fever symptoms (finding) |
| C0015967 | Fever |
| C1961131 | Cough, CTCAE |
| C0010200 | Coughing |
| C0392171 | Influenza-like symptoms |
| C4554631 | Nasal Congestion, CTCAE |
| C0027424 | Nasal congestion (finding) |
| C0231218 | Malaise |
| C4553950 | Flu Like Symptoms, CTCAE |
| C0850149 | Dry cough |
| C0015672 | Fatigue |
| C1321013 | Hydration status |
| C4552746 | Sore Throat, CTCAE |
| C0242429 | Sore Throat |
| C1963090 | Dehydration, CTCAE |
| C1260880 | Rhinorrhea |
| C4554645 | Fatigue, CTCAE 5.0 |
| C0239134 | Productive Cough |
| C0037090 | Signs and Symptoms, Respiratory |
| C0085593 | Chills |
| C4553185 | Chills, CTCAE |
| C0013404 | Dyspnea |
| C0043144 | Wheezing |
| C4553925 | Wheezing, CTCAE |
| C0231835 | Tachypnea |
| C4552662 | Rhinorrhea, CTCAE |
| C0743973 | FEVER HIGH (finding) |
| C4552938 | Productive Cough, CTCAE |
| C1277295 | Cough with fever |
| C0859927 | Increased work of breathing |
| C4552989 | Malaise, CTCAE |
| C0425470 | Intercostal Retractions |
| C0239133 | Hacking cough |
| C1963140 | Hypoxia, CTCAE |

## 3 Methods

We want to know *P*_*pop*_(*infected*), the probability that an individual in the general population (indicated by the subscript “*pop*”) is infected with a given disease *d*, such as COVID-19. The rate of a disease like COVID-19 can vary considerably among demographic groups. To adjust for this subgroup variation, we use a weighted formula:

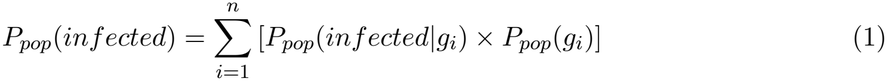

where *g*_1_, …, *g*_*i*_, …, *g*_*n*_ are demographic groups, *P*_*pop*_(*infected*|*g*_*i*_) is the conditional probability that someone in group *g*_*i*_ of the population is currently infected with disease *d*, and *P*_*pop*_(*g*_*i*_) is the probability that someone of the population is in group *g*_*i*_. We can estimate *P*_*pop*_(*g*_*i*_) from public sources, such as census data. Estimating *P*_*pop*_(*infected*|*g*_*i*_) is more challenging. Let *P*_*ED*_(*infected*|*g*_*i*_) be the probability that an individual is infected with disease *d* given that they are in group *g*_*i*_ and came to the ED due to trauma. We *assume that trauma affects individuals randomly within each demographic group g*_*i*_ *in the population*. By doing so, we can use *P*_*ED*_(*infected*|*g*_*i*_) as an unbiased estimate of *P*_*pop*_(*infected*|*g*_*i*_) and Equation 1 becomes:

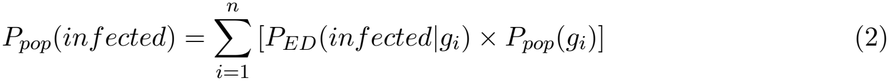

Assuming that individuals are tested randomly within each age group, we estimate *P*_*ED*_(*infected*|*g*_*i*_) from ED testing data as follows:

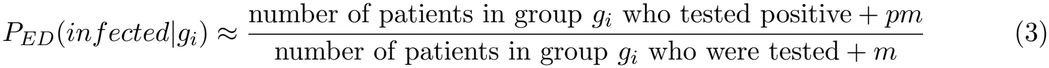

The terms *pm* and *m* are smoothing terms that are included to avoid overreliance on small sample sizes. The value *m* represents the size of an imaginary prior sample, and *p* is the belief in the fraction infected in that sample. These values are selected based on expert judgement. Note that *P*_*ED*_(*infected*|*g*_*i*_) approaches *p* as the number of tested patients approaches zero.

Note that we use census data to estimate each *P*_*pop*_(*g*_*i*_) and ED data to estimate the value for each *P*_*ED*_(*infected*|*g*_*i*_). We do this because different demographic groups are affected by trauma at different rates as shown in Figure 1. However, once they are in the ED, we assume they are tested randomly within each group.

**Figure 1:**
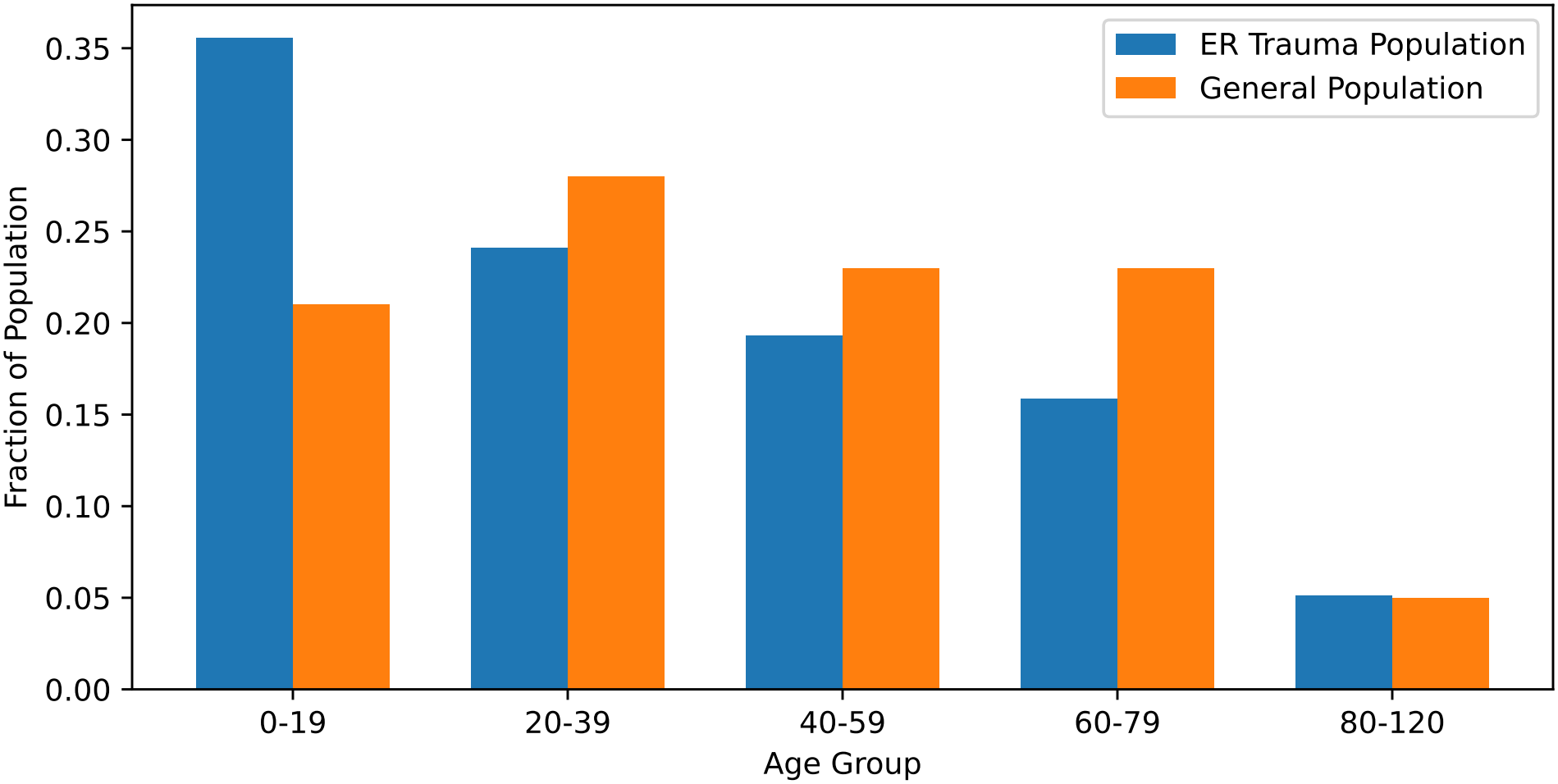
Proportions of age groups in Allegheny County and ED population during 2021.

If a random subset of trauma patients seen in the ED are selected for testing, Equations 2 and 3 will be sufficient for estimating the fraction infected in the entire population. However, in a realistic setting where patients are tested at different rates based on different clinical criteria, we need to adjust for testing bias.

Suppose the set of patients in group *g*_*i*_ is divided into clinical subgroups *g*_*i*,1_, …, *g*_*i,j*_, …, *g*_*i,m*_, where each *g*_*i,j*_ is tested at a different rate (but testing is performed randomly within each clinical subgroup). Then:

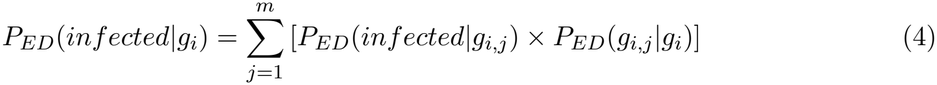

If the set *g*_*i,j*_ has *p*_*i,j*_ positive tests and *t*_*i,j*_ total tests, then *P*_*ED*_(*infected*|*g*_*i,j*_) = *p*_*i,j*_*/t*_*i,j*_. Also, *P*_*ED*_(*g*_*i,j*_|*g*_*i*_) = |*g*_*i,j*_|*/*|*g*_*i*_|. Thus:

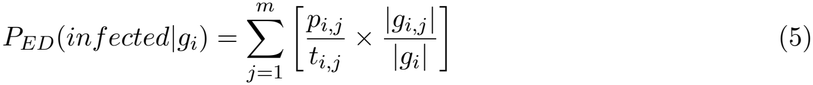

Rearranging terms results in the following:

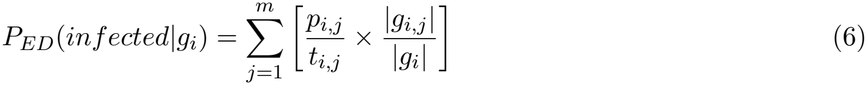

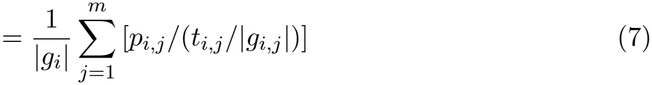

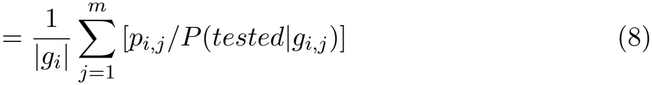

Thus, Equation 5 is an instance of inverse probability weighting [6], a standard technique to adjust for selection bias. Returning to Equation 5, we can avoid overreliance on small samples sizes as follows:

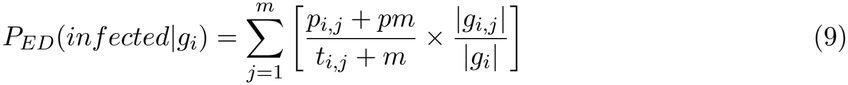

where *p* and *m* are as above.

When patients are not randomly selected for testing (within a demographic group), but are selected based on clinical criteria relevant to the disease being tracked, this adjustment is necessary. For instance, suppose that we are tracking COVID-19 (as we do below), and suppose there are 100 patients, 20 with evidence of ARI and the remaining 80 without. Also, suppose that 10 of the patients with evidence of ARI are tested (a 50% testing rate), with 9 positive (at 90% positivity rate). Further, suppose that 20 of the patients with no evidence of ARI are tested (a 25% testing rate), with 1 positive (a 10% positivity rate). Then, naively, 10 of 30 tests performed were positive, giving a positivity rate of about 33%. However, we would expect 18 of the patients with evidence of ARI to be infected, and 4 of the patients with no evidence of ARI to be infected, giving only 22 infected patients out of 100, with an infection rate of 22%. Clearly, the ARI patients (with a high rate of infection) were overtested relative to the non-ARI patients.

## 4 Illustration

We illustrate this method with data for the two week period ending December 18, 2021 (MMWR weeks 49 and 50) using the data described above in Section 2. Table 3 shows the ED data for that period. We used five age groups *g*_1_, …, *g*_5_ (0-19, 20-39, 40-59, 60-79, ≥80) and two clinical subgroups 1 and 2 (evidence of ARI and no evidence of ARI). For instance, the third data line of Table 3 shows the following for age group *g*_3_ (ages 40-59): there were 211 ED patients in this age group, 109 with evidence of ARI with 1 positive test out of 18 tests administered, and 102 with no evidence of ARI with 0 positive tests out of 5 tests administered.

**Table 3:** Counts of laboratory tests and clinical groups in the ED for the two week period ending December 18, 2021.

| *g<sub>i</sub>* | age group | \|*g<sub>i</sub>*\| | \|*g*<sub>*i*1</sub>\| | *p*<sub>*i*1</sub> | *t*<sub>*i*1</sub> | \|*g*<sub>*i*2</sub>\| | *p*<sub>*i*2</sub> | *t*<sub>*i*2</sub> |
|---|---|---|---|---|---|---|---|---|
| *g*<sub>1</sub> | 0-19 | 415 | 24 | 0 | 1 | 391 | 0 | 4 |
| *g*<sub>2</sub> | 20-39 | 287 | 126 | 0 | 9 | 161 | 0 | 6 |
| *g*<sub>3</sub> | 40-59 | 211 | 109 | 1 | 18 | 102 | 0 | 5 |
| *g*<sub>4</sub> | 60-79 | 173 | 105 | 2 | 8 | 68 | 1 | 14 |
| *g*<sub>5</sub> | 80-120 | 70 | 40 | 3 | 14 | 30 | 0 | 9 |

Expanding the sum in Equation 9 for the two clinical subgroups (evidence of ARI and no evidence of ARI) gives:

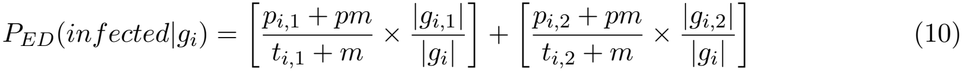

There are five instances of Equation 10 (one for each demographic group). With *m* and *p* set to 10 and 0.05, respectively, these are:

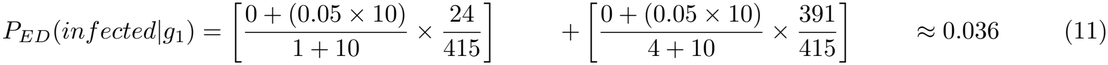

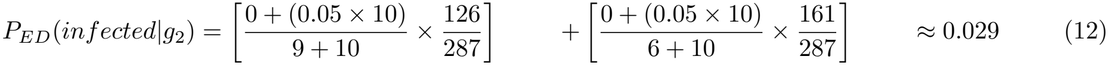

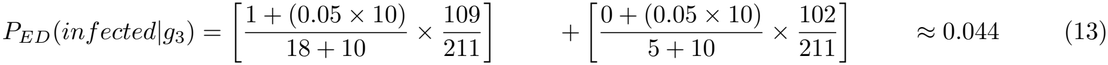

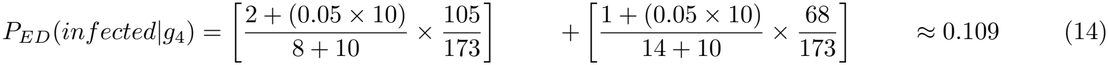

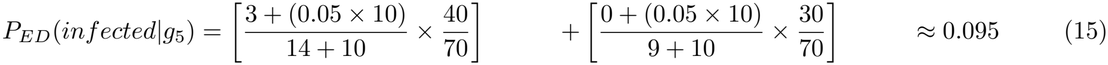

Table 4 shows the fraction of the population of Allegheny County for each age group (estimated from census data). We use these values for *P*_*pop*_(*g*_1_), …, *P*_*pop*_(*g*_5_). Combining these values with the results from Equations 11-15 to solve Equation 2 leads to the following result:

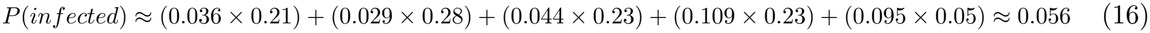

We note that the time period we selected for this illustration corresponds to the emergence of the Omicron variant of COVID-19 in the United States. Omicron was a highly contagious variant of COVID-19 that accounts for the dramatic increase as reflected in our model as well as the CDC data.

**Table 4:** Proportions of age groups in Allegheny County.

| *g<sub>i</sub>* | age group | fraction |
|---|---|---|
| *g*<sub>1</sub> | 0-19 | 0.21 |
| *g*<sub>2</sub> | 20-39 | 0.28 |
| *g*<sub>3</sub> | 40-59 | 0.23 |
| *g*<sub>4</sub> | 60-79 | 0.23 |
| *g*<sub>5</sub> | 80-120 | 0.05 |

## 5 Results

We implemented this method using data from the year 2021 for Allegheny County Pennsylvania. We compared these results with the CDC’s estimates for the same time period [7].

Because trauma affects different age groups at different rates, we adjusted for this demographic difference. We assume these are the only demographic groups we need to adjust for. We use the age groups 0-19, 20-39, 40-59, 60-79, and ≥80 for this purpose. We also adjusted for testing bias. In our data, trauma patients who had evidence of ARI were more likely to be tested. We assume this is the only clinical group we need to adjust for.

Figure 2 shows the results of applying Equations 2 and 9 using ED data from the year 2021 to derive this method’s estimate of the infection rate in the population. Data are combined and analyzed every two weeks. The values of *m* and *p* were 10 and 0.05, respectively. The bottom x-axis shows the ending month/date for each of these intervals, and the top x-axis is the number of the corresponding MMWR week. The 90% highest density interval (HDI) is calculated using bootstrapping with 100 resamples. The orange line shows the CDC’s estimated infection rate for Allegheny County, Pennsylvania for reference [7]. The mean absolute difference between these results and the CDC results is 0.021 with a 90% HDI of [0.018, 0.025] calculated using bootstrapping with 100 resamples.

**Figure 2:**
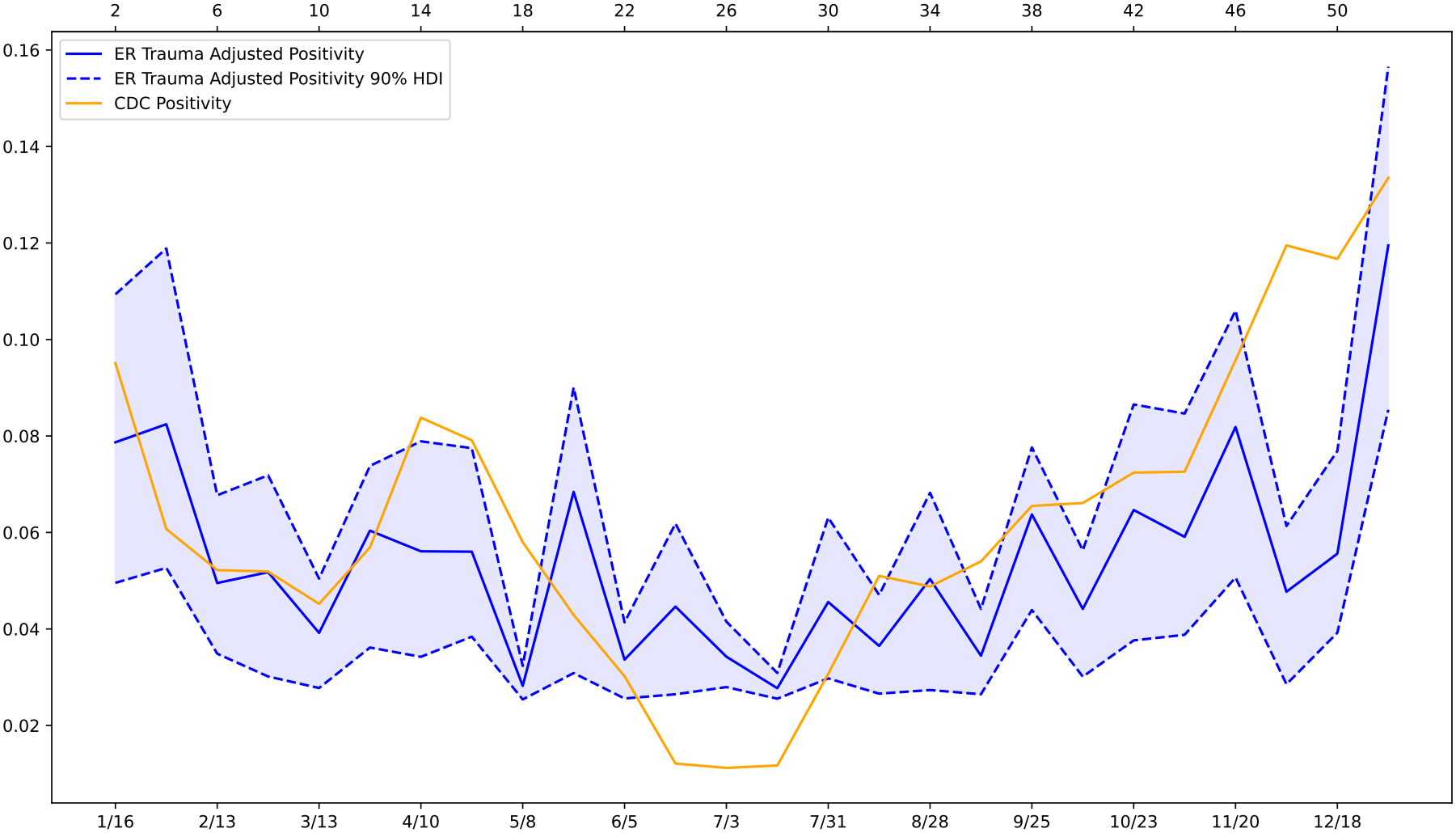
Estimates of the COVID-19 infection rate in Allegheny County during 2021 according to the method introduced in this paper (blue) and the CDC (orange)

## 6 Discussion

We introduced a simple, inexpensive method to estimate the infection rate of a pathogen in the general population. We make the following assumptions: ED data are available, the ED population is representative of the broader population of interest regarding the infection rate of disease *d*, we know all relevant demographic groups in which the infection rate varies, and we know all relevant clinical groups in which the testing rate varies. The results of applying our method to ED data collected during 2021 were in general agreement with the results of large-scale public testing during that time period. This indicates that our method is a reasonable alternative to large testing campaigns. Furthermore, our method is far less expensive to administer. There are some differences between our results and those from public testing. For instance, our method indicates a slightly lower infection rate most weeks. Also, our method indicated a strong increase in the infection rate (probably due to the Omicron variant in December 2021) somewhat later than public testing indicated. These can be topics of further research. In the future, this method could be readily deployed during a pandemic or public health emergency.

## Data Availability

The data used in this project are protected health information and therefore cannot be shared externally

## 7 Acknowledgements

This research was supported by grant R01LM013509 (Automated Surveillance of Overlapping Outbreaks and New Outbreak Diseases) from the National Library of Medicine (NLM) of the U.S. National Institutes of Health (NIH). Ye Ye also received support from NLM grant R00LM013383 (Transfer Learning to Improve the Re-usability of Computable Biomedical Knowledge). Harry Hochheiser also received support from NIGMS grant U24GM132013 and R24GM153920 (MIDAS Coordination Center). Marian Michaels also received support from CDC grant U01IP001152 (New Vaccine Surveillance Network). Jessi Espino also received support from CDC grant 5U01IP001184 (Evaluating Respiratory Virus Vaccine Effectiveness in a Large, Diverse Healthcare System). Emergency department visit data were retrieved through the University of Pittsburgh Health Record Research Request service, which was supported by the University of Pittsburgh Clinical and Translational Science Institute under NIH grant UL1TR001857. The funders had no involvement in the study design, data collection, analysis, interpretation of the results, or manuscript preparation.

## References

[1] Mallapaty, S. How deadly is the coronavirus? Scientists are close to an answer. Nature 582 467–468, 2020. doi:10.1038/d41586-020-01738-2

[2] Havers FP, Reed C, Lim T, et al. Seroprevalence of antibodies to SARS-CoV-2 in 10 sites in the United States, March 23-May 12, 2020. JAMA Internal Medicine, Published online July 21, 2020. doi:10.1001/jamainternmed.2020.4130

[3] Rosenberg ES, Tesoriero JM, Rosenthal EM, et al. Cumulative incidence and diagnosis of SARS-CoV-2 infection in New York. Annals of Epidemiology 48, 2020. doi:10.1016/j.annepidem.2020.06.004

[4] Russell TW, Hellewell J, Jarvis CI et al. Estimating the infection and case fatality ratio for coronavirus disease (COVID-19) using age-adjusted data from the outbreak on the Diamond Princess cruise ship, February 2020. Eurosurveillance 25 (12), 2020. doi:10.2807/1560-7917.ES.2020.25.12.2000256

[5] Aronson AR, Lang FM. Overview of MetaMap: Historical perspective and recent advances. journal of the american medical informatics association, 17(3), 2010. doi: 10.1136/jamia.2009.002733, PMCID: PMC2995713

[6] Chesnaye NC, Stel VS, Tripepi G, Dekker FW, Fu EL, Zoccali C, Jager KJ. An introduction to inverse probability of treatment weighting in observational research. Clinical Kidney Journal, 15(1), 2021. doi: 10.1093/ckj/sfab158, PMID: 35035932, PMCID: PMC8757413

[7] https://www.cdc.gov/coronavirus/2019-ncov/hcp/faq.html File accessed on February 6, 2023.

